# From Local Predictors to a Hybrid EuroSCORE II: Development and Validation of an Adapted Risk Model for Isolated Coronary Artery Bypass Grafting in Algeria

**DOI:** 10.64898/2026.12.15.26370524

**Authors:** Khaled Khacha, Chafik Jalel Benharrats, Abdelhak Lakehal, Mohamed El Amine Nouar

**Author notes:** Corresponding Author: Khaled Khacha, MD Department of Cardiac Surgery, Mustapha Pacha University Hospital Place du 1er Mai 1945, Sidi M’Hamed, 16000, Algiers, Algeria.

## Abstract

**Objectives:** International risk models frequently show poor calibration in non-Western populations. This study aimed to evaluate the EuroSCORE II, Logistic EuroSCORE, and STS-PROM, derive a local risk model, and validate a novel hybrid EuroSCORE II using Firth’s penalized logistic regression for isolated coronary artery bypass grafting (CABG) in Algeria.

**Methods:** We analyzed 252 consecutive patients undergoing isolated CABG at a tertiary cardiac center in Algeria (2014–2024). Independent local predictors of in-hospital mortality were identified using Firth’s penalized likelihood method and integrated with the logit-transformed EuroSCORE II. Discrimination (AUC, DeLong test), calibration (intercept, slope, Brier score), reclassification (NRI, IDI), and optimism-corrected decision curve analysis (DCA) were assessed, with internal validation via 1,000 bootstrap resamples and repeated stratified 5-fold cross-validation (100 repeats).

**Results:** Observed in-hospital mortality was 5.16% (13/252). All international scores substantially underestimated mortality (observed-to-expected ratios: 3.79 for EuroSCORE II, 2.26 for Logistic EuroSCORE, and 4.73 for STS-PROM). A pure local Firth model incorporating Canadian Cardiovascular Society (CCS) angina class and recent myocardial infarction (< 90 days) achieved an AUC of 0.863 (likelihood ratio χ² = 26.41). Integrating these predictors into the hybrid EuroSCORE II significantly improved model fit (χ² = 36.02, p < 0.001), discrimination (apparent AUC 0.919, DeLong p = 0.003 vs. EuroSCORE II; bootstrap-corrected AUC 0.901; cross-validated AUC 0.879), and calibration (intercept 0.129; slope 1.079; bootstrap-corrected slope 1.010; apparent Brier score 0.036, bootstrap-corrected 0.042), yielding a 98.0% negative predictive value and +0.756 categorical NRI at the exploratory 6.40% threshold, alongside superior optimism-corrected DCA net benefit (1%– 25%).

**Conclusions:** Updating the EuroSCORE II with local markers of coronary instability via Firth’s penalized regression markedly enhances mortality prediction and clinical utility after isolated CABG in Algerian patients.

**Visual Abstract Summary (Central Message):**

- **Key Question:** Does updating the EuroSCORE II with local predictors via Firth’s penalized regression improve mortality risk prediction in Algerian patients undergoing isolated CABG?
- **Key Findings:** In 252 patients (in-hospital mortality 5.16%), the hybrid EuroSCORE II incorporating recent myocardial infarction (< 90 days) and CCS Class III angina outperformed the original EuroSCORE II (apparent AUC 0.919 vs. 0.806, *p* = 0.003; calibration slope 1.079 vs. 1.99).
- **Take-Home Message:** Integrating local markers of coronary instability into the EuroSCORE II provides superior risk stratification compared with standard or purely local models.

## Introduction

Accurate preoperative risk stratification lies at the heart of modern cardiac surgery, where every operative indication represents a complex ethical and clinical balance between therapeutic benefit and potentially fatal complications. As advances in surgical techniques and perioperative intensive care have expanded surgical eligibility to older, frailer patients presenting with heavy burdens of diabetes mellitus and renal impairment, clinical intuition alone is no longer sufficient. Objective risk models translate clinical complexity into concrete probabilities, supporting transparent patient counseling, genuinely informed consent, and tailored allocation of intensive care resources.

In patients undergoing isolated coronary artery bypass grafting (CABG), international risk models, most notably the European System for Cardiac Operative Risk Evaluation II (EuroSCORE II), the Logistic EuroSCORE, and the Society of Thoracic Surgeons Predicted Risk of Mortality (STS-PROM), serve as global benchmarks [1–4]. However, these algorithms were derived predominantly from Western European and North American cohorts, and regional validation studies as well as meta-analyses have consistently shown that they exhibit suboptimal calibration and reduced predictive accuracy when transposed to non-Western populations, including in earlier preliminary investigations conducted at our own institution in Algeria by Boukhmis et al. [5, 6] and across international meta-analyses and Asian cohorts [7–9]. In Algeria, patients referred for isolated CABG often present with a high burden of diabetes mellitus, diffuse multivessel disease, and advanced symptomatic coronary instability that may not be fully captured by Western scoring weights.

To address such population heterogeneity, Transparent Reporting of a multivariable prediction model for Individual Prognosis Or Diagnosis (TRIPOD) guidelines [10] recommend either recalibrating existing models or developing de novo local models. Yet, simple intercept-slope logistic recalibration cannot incorporate missing region-specific predictors, whereas purely local models derived from moderate-sized cohorts risk overfitting and losing baseline physiological granularity. Model updating, integrating independent local predictors into an established international score, offers a rigorous hybrid alternative [11–13]. Therefore, the aims of this study were threefold: (1) to evaluate the external performance and logistic recalibration of the EuroSCORE II, Logistic EuroSCORE, and STS-PROM in an Algerian isolated CABG cohort; (2) to derive a pure local risk model using Firth’s penalized logistic regression; and (3) to develop and validate a novel hybrid EuroSCORE II model tailored to our clinical reality.

## Patients and Methods

### Study Population and Ethical Statement

This ambispective observational cohort study included 252 consecutive adult patients who underwent isolated coronary artery bypass grafting (CABG; including both on-pump and off-pump procedures) at the Department of Cardiac Surgery, Mustapha Pacha University Hospital (Algiers, Algeria), between January 2014 and December 2024. Patients undergoing concomitant valvular surgery, aortic replacement, left ventricular aneurysmectomy, or procedures for active infective endocarditis were excluded. Data were retrospectively analyzed from a prospectively maintained institutional registry for patients operated on between January 2014 and June 2022, and collected prospectively from July 2022 to December 2024. The study was conducted in accordance with the principles of the Declaration of Helsinki and was formally approved as a doctoral research project by the Scientific Council of the Faculty of Medicine, University of Algiers 1 (approved in July 2022). In accordance with national regulations for observational studies utilizing anonymized clinical records, a separate institutional review board (IRB) reference number and individual written informed consent were waived. Complete preoperative and in-hospital outcome data were available for all 252 consecutive patients (0% missing values).

### Clinical Definitions and Endpoints

Preoperative demographic, clinical, biological, echocardiographic, and angiographic data were collected using standardized definitions aligned with the EuroSCORE II and STS registries. Angina severity was graded according to the Canadian Cardiovascular Society (CCS) classification (Classes 0 to IV), and dyspnea according to the New York Heart Association (NYHA) functional classification. Unstable angina was defined strictly according to EuroSCORE II criteria as rest angina requiring intravenous nitrates until arrival in the anesthetic room. Recent myocardial infarction (MI) was defined as an acute MI occurring within 90 days prior to surgery. Left ventricular ejection fraction (LVEF) was categorized as preserved (≥ 50%), moderately impaired (30–49%), or severely impaired (< 30%). The cardiometabolic triad was defined as the concomitant presence of systemic hypertension, diabetes mellitus, and renal impairment.

For each patient, individual predicted mortality probabilities were computed using the EuroSCORE II, the STS-PROM algorithm, and the original Logistic EuroSCORE, the latter included solely as a historical comparative benchmark, as it has been superseded by the EuroSCORE II in contemporary European clinical guidelines. The primary study endpoint was all-cause in-hospital mortality, defined as death from any cause occurring during the index hospitalization or within 30 days postoperatively.

### Statistical Analysis

Continuous variables were assessed for normality and expressed as mean ± standard deviation (SD) or median with interquartile range (IQR), and compared using the Student’s *t*-test or Wilcoxon rank-sum test, as appropriate. Categorical variables were presented as counts and percentages and compared using Pearson’s chi-squared test or Fisher’s exact test.

Model performance was evaluated across two complementary domains in accordance with TRIPOD recommendations:

1. **Discrimination:** Assessed by constructing receiver operating characteristic (ROC) curves and calculating the area under the curve (AUC) with 95% confidence intervals (CIs) and standard errors (SE). Pairwise comparisons between AUCs were performed using the non-parametric DeLong test [14]. Optimal clinical cut-offs were determined using the Youden index.
2. **Calibration and Overall Accuracy:** Assessed using the observed-to-expected (O/E) mortality ratio, the Brier score (measuring overall prediction error), and logistic calibration plots estimating the calibration intercept (α, ideal = 0) and calibration slope (β, ideal = 1) via the calibration model:

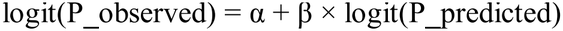

To evaluate standard model updating, international scores were recalibrated using both standard maximum likelihood logistic regression (Cox calibration method) [15] and Firth’s penalized likelihood method as a sensitivity analysis. Consistent with recent cardiothoracic risk-modeling studies addressing low event rates in single-center CABG cohorts, multivariable logistic regression was performed using Firth’s penalized maximum likelihood estimation [16, 17] to mitigate small-sample bias and quasi-complete separation resulting from the low event count (*n* = 13 deaths). Firth’s method modifies the standard log-likelihood function l(β) by adding a Jeffreys invariant prior penalty:

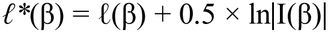

where I(β) denotes the Fisher information matrix, producing finite, bias-reduced odds ratios (ORs) and profile-penalized likelihood 95% CIs. Candidate preoperative variables showing clinical relevance and a univariable association at *p* < 0.10 entered backward stepwise selection retaining variables with *p* < 0.05 or major prognostic significance. In univariable screening, angina severity was initially evaluated as a binary composite (CCS Class III–IV vs. Class 0–II), whereas the full 5-category CCS classification (using Class 0 as reference) was entered into the multivariable Firth model to preserve clinical granularity across angina severity levels.

Finally, model updating (hybrid extension) was executed by fitting a Firth-penalized multivariable logistic regression combining the logit-transformed EuroSCORE II with recent MI (< 90 days) and the full 5-category CCS angina classification (using Class 0 as reference):

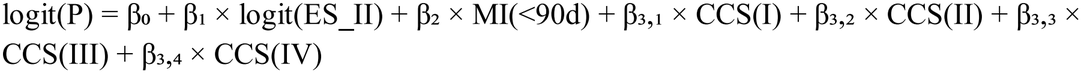

where P = 1 / [1 + exp(−logit(P))] denotes the predicted probability of in-hospital mortality, and MI(<90d) and CCS(I–IV) are binary indicator variables (1 if present, 0 otherwise).

Nested models were compared using the likelihood ratio chi-squared (χ²) test. Internal validation of the hybrid Firth model was performed using 1,000 bootstrap resamples in accordance with TRIPOD recommendations to quantify optimism and derive an optimism-corrected AUC and calibration slope. All statistical analyses were performed using R software (version 4.5.1, R Foundation for Statistical Computing, Vienna, Austria), with a two-sided *p*-value < 0.05 considered statistically significant.

To evaluate clinical utility and incremental reclassification over the unadjusted EuroSCORE II, we computed continuous and categorical net reclassification improvement (NRI; evaluated at the exploratory cohort-derived Youden threshold of 6.40%) and integrated discrimination improvement (IDI), with 95% confidence intervals (CIs) derived from 1,000 bootstrap resamples. Decision curve analysis (DCA) was constructed across clinically relevant mortality probability thresholds (1% to 25%) to quantify net clinical benefit relative to “treat all” and “treat none” strategies. To prevent optimistic bias in evaluating the newly derived hybrid model, its net benefit curve was optimism-corrected using 1,000 bootstrap resamples by refitting the Firth model within each bootstrap sample and subtracting the mean threshold-specific optimism from the apparent net benefit, whereas the unadjusted EuroSCORE II was evaluated directly as an external benchmark. Additionally, internal stability was cross-checked using repeated stratified 5-fold cross-validation (100 repeats), in which the Firth model was fully refitted within each training fold and evaluated on pooled out-of-fold predictions.

## Results

### Baseline Characteristics and Mortality Kinetics

A total of 252 consecutive patients undergoing isolated CABG were analyzed (median age: 60 years [IQR: 54–67]; 83% [209/252] male). The cohort exhibited a high prevalence of cardiovascular risk factors, including systemic hypertension (74% [186/252]), diabetes mellitus (65% overall [164/252]: 15% insulin-dependent and 50% non-insulin-dependent), and three-vessel coronary artery disease (73% [183/252]) (Table 1). Subgroup analysis of age according to left ventricular systolic function showed no significant difference between patients with impaired LVEF < 50% (mean age: 59.3 ± 8.8 years) and those with preserved LVEF ≥ 50% (mean age: 60.6 ± 8.7 years; *p* = 0.361), with the single case of severe LV dysfunction (LVEF < 30%) occurring in a 43-year-old patient.

**Table 1.**
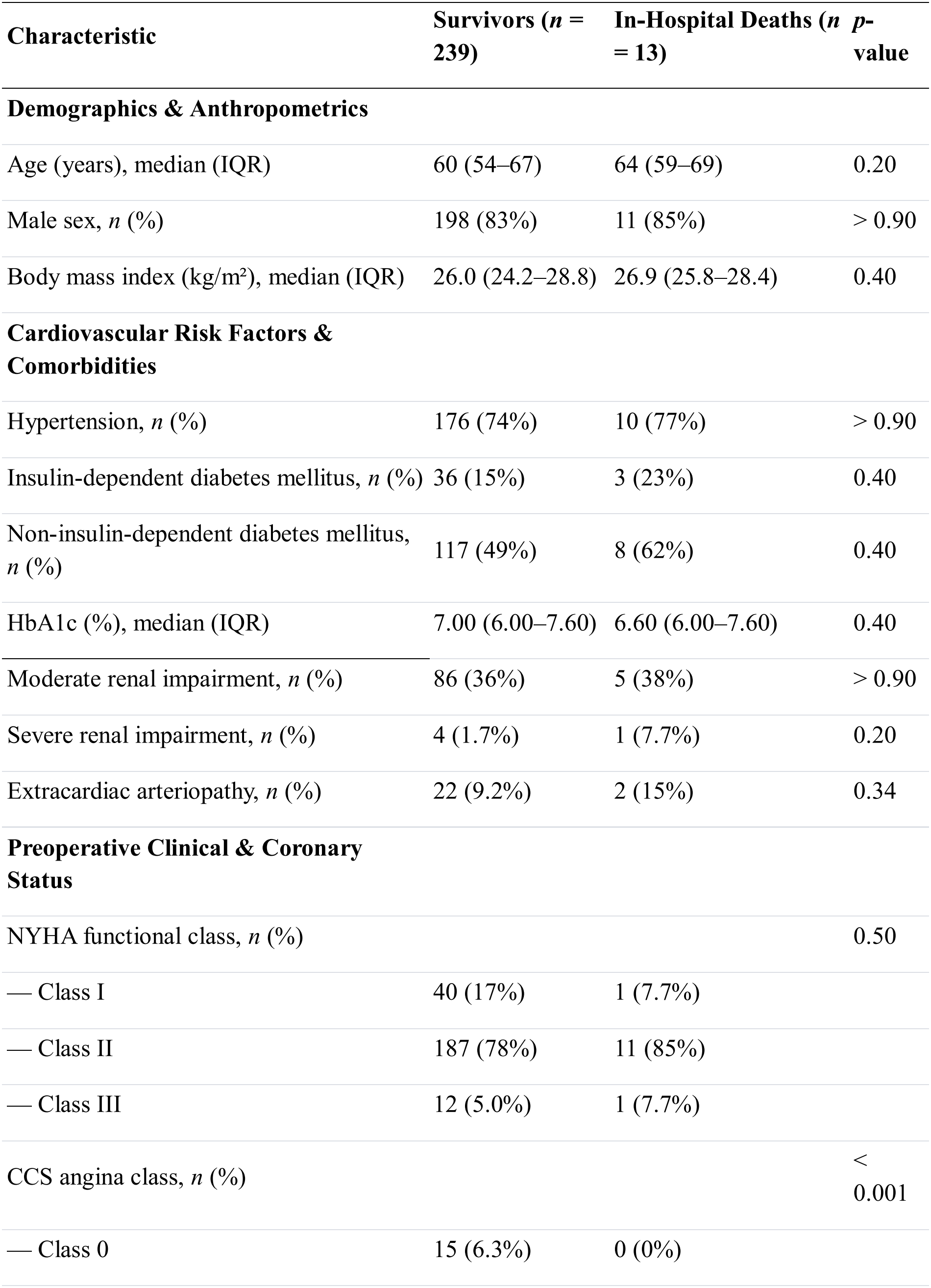
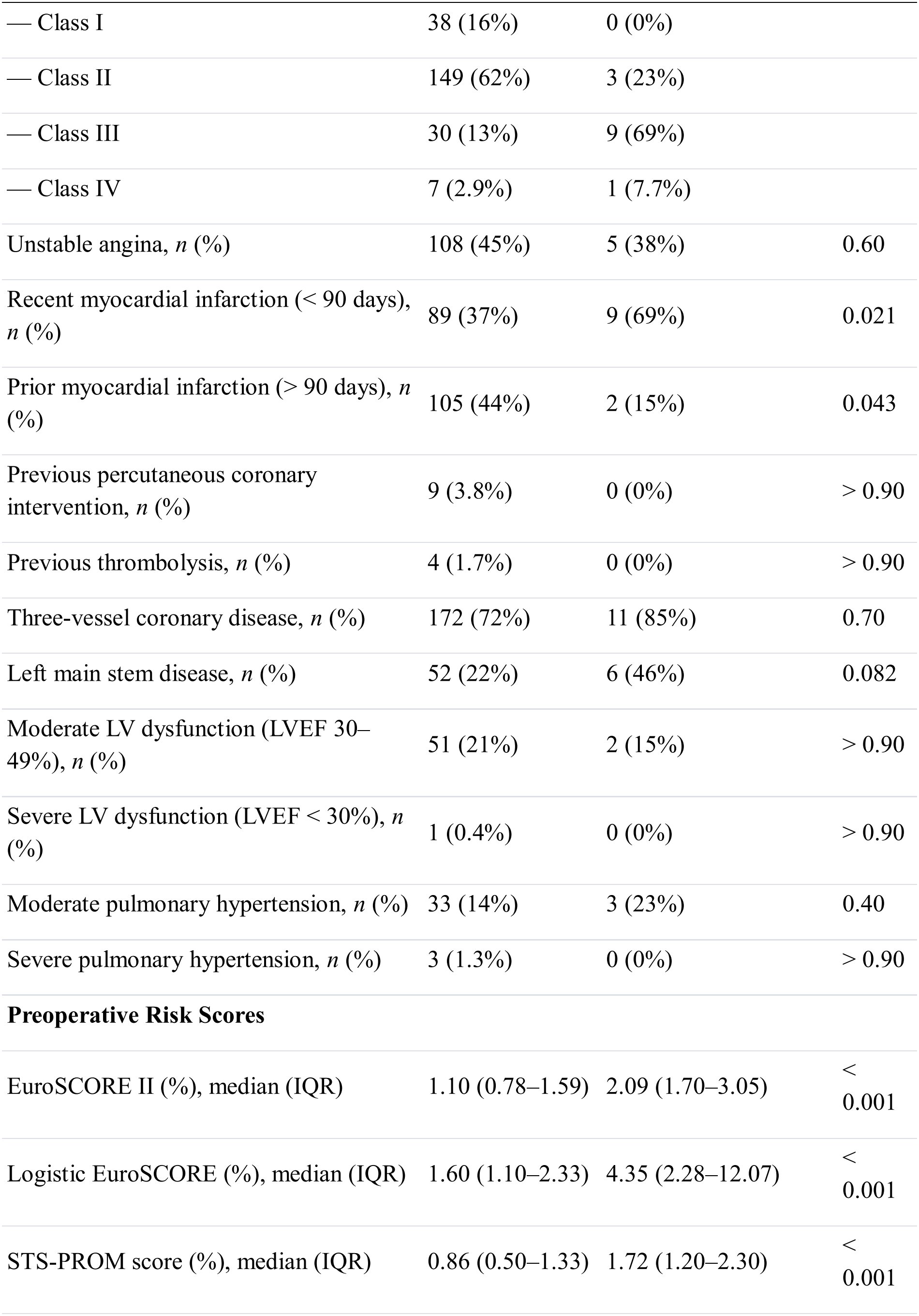
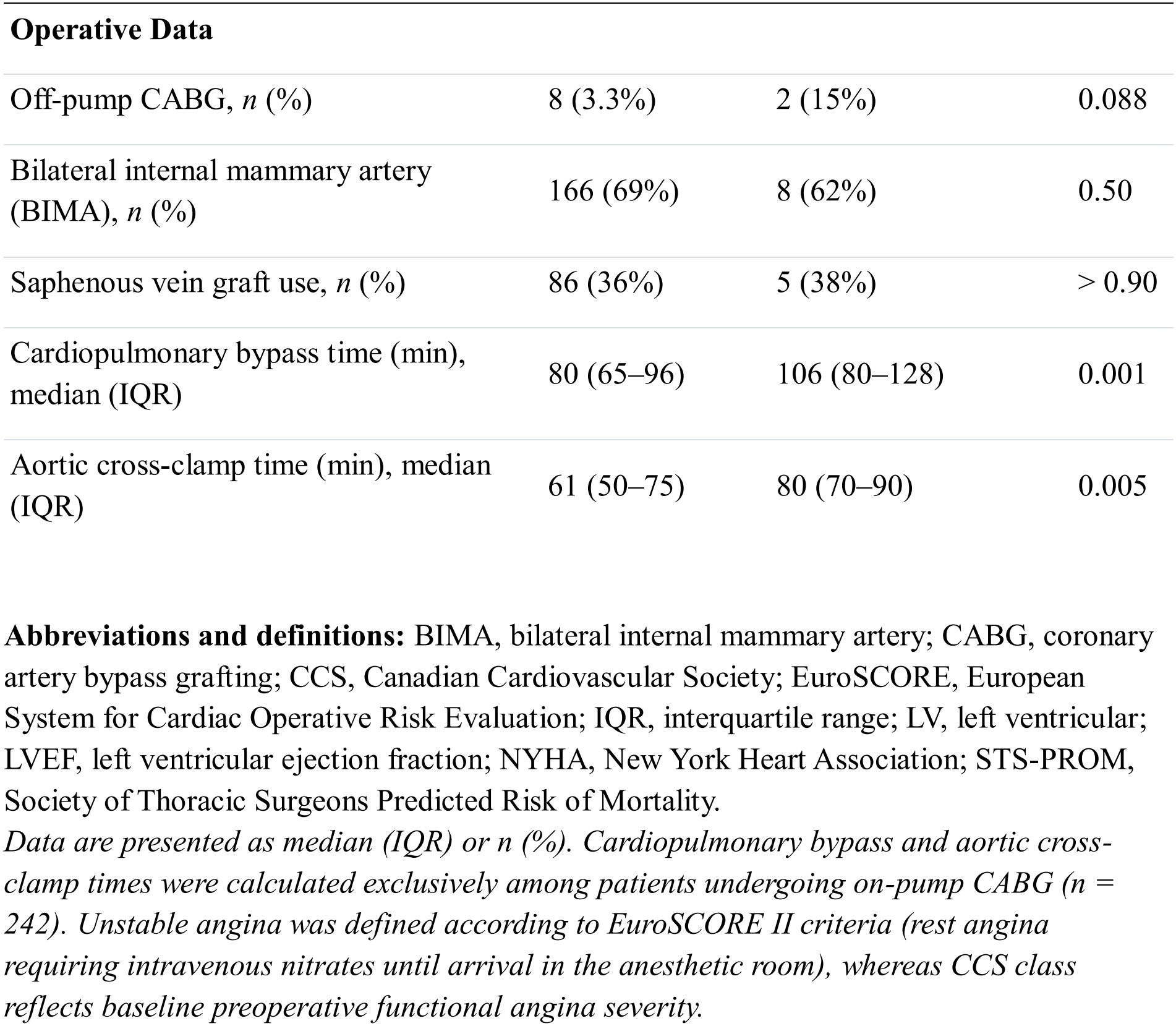
Preoperative Baseline Characteristics, Risk Scores, and Operative Data of the Study Cohort (*N* = 252)

| **Characteristic** | **Survivors (*n* = 239)** | **In-Hospital Deaths (*n* = 13)** | ***p*-value** |
|---|---|---|---|
| **Demographics & Anthropometrics** |  |  |  |
| Age (years), median (IQR) | 60 (54–67) | 64 (59–69) | 0.20 |
| Male sex, *n* (%) | 198 (83%) | 11 (85%) | > 0.90 |
| Body mass index (kg/m<sup>2</sup>), median (IQR) | 26.0 (24.2–28.8) | 26.9 (25.8–28.4) | 0.40 |
| **Cardiovascular Risk Factors & Comorbidities** |  |  |  |
| Hypertension, *n* (%) | 176 (74%) | 10 (77%) | > 0.90 |
| Insulin-dependent diabetes mellitus, *n* (%) | 36 (15%) | 3 (23%) | 0.40 |
| Non-insulin-dependent diabetes mellitus, *n* (%) | 117 (49%) | 8 (62%) | 0.40 |
| HbA1c (%), median (IQR) | 7.00 (6.00–7.60) | 6.60 (6.00–7.60) | 0.40 |
| Moderate renal impairment, *n* (%) | 86 (36%) | 5 (38%) | > 0.90 |
| Severe renal impairment, *n* (%) | 4 (1.7%) | 1 (7.7%) | 0.20 |
| Extracardiac arteriopathy, *n* (%) | 22 (9.2%) | 2 (15%) | 0.34 |
| **Preoperative Clinical & Coronary Status** |  |  |  |
| NYHA functional class, *n* (%) |  |  | 0.50 |
| — Class I | 40 (17%) | 1 (7.7%) |  |
| — Class II | 187 (78%) | 11 (85%) |  |
| — Class III | 12 (5.0%) | 1 (7.7%) |  |
| CCS angina class, *n* (%) |  |  | < 0.001 |
| — Class 0 | 15 (6.3%) | 0 (0%) |  |
| — Class I | 38 (16%) | 0 (0%) |  |
| — Class II | 149 (62%) | 3 (23%) |  |
| — Class III | 30 (13%) | 9 (69%) |  |
| — Class IV | 7 (2.9%) | 1 (7.7%) |  |
| Unstable angina, *n* (%) | 108 (45%) | 5 (38%) | 0.60 |
| Recent myocardial infarction (< 90 days), *n* (%) | 89 (37%) | 9 (69%) | 0.021 |
| Prior myocardial infarction (> 90 days), *n* (%) | 105 (44%) | 2 (15%) | 0.043 |
| Previous percutaneous coronary intervention, *n* (%) | 9 (3.8%) | 0 (0%) | > 0.90 |
| Previous thrombolysis, *n* (%) | 4 (1.7%) | 0 (0%) | > 0.90 |
| Three-vessel coronary disease, *n* (%) | 172 (72%) | 11 (85%) | 0.70 |
| Left main stem disease, *n* (%) | 52 (22%) | 6 (46%) | 0.082 |
| Moderate LV dysfunction (LVEF 30–49%), *n* (%) | 51 (21%) | 2 (15%) | > 0.90 |
| Severe LV dysfunction (LVEF < 30%), *n* (%) | 1 (0.4%) | 0 (0%) | > 0.90 |
| Moderate pulmonary hypertension, *n* (%) | 33 (14%) | 3 (23%) | 0.40 |
| Severe pulmonary hypertension, *n* (%) | 3 (1.3%) | 0 (0%) | > 0.90 |
| **Preoperative Risk Scores** |  |  |  |
| EuroSCORE II (%), median (IQR) | 1.10 (0.78–1.59) | 2.09 (1.70–3.05) | < 0.001 |
| Logistic EuroSCORE (%), median (IQR) | 1.60 (1.10–2.33) | 4.35 (2.28–12.07) | < 0.001 |
| STS-PROM score (%), median (IQR) | 0.86 (0.50–1.33) | 1.72 (1.20–2.30) | < 0.001 |
| **Operative Data** |  |  |  |
| Off-pump CABG, *n* (%) | 8 (3.3%) | 2 (15%) | 0.088 |
| Bilateral internal mammary artery (BIMA), *n* (%) | 166 (69%) | 8 (62%) | 0.50 |
| Saphenous vein graft use, *n* (%) | 86 (36%) | 5 (38%) | > 0.90 |
| Cardiopulmonary bypass time (min), median (IQR) | 80 (65–96) | 106 (80–128) | 0.001 |
| Aortic cross-clamp time (min), median (IQR) | 61 (50–75) | 80 (70–90) | 0.005 |

**Abbreviations and definitions:** BIMA, bilateral internal mammary artery; CABG, coronary artery bypass grafting; CCS, Canadian Cardiovascular Society; EuroSCORE, European System for Cardiac Operative Risk Evaluation; IQR, interquartile range; LV, left ventricular; LVEF, left ventricular ejection fraction; NYHA, New York Heart Association; STS-PROM, Society of Thoracic Surgeons Predicted Risk of Mortality.
*Data are presented as median (IQR) or n (%). Cardiopulmonary bypass and aortic cross-clamp times were calculated exclusively among patients undergoing on-pump CABG (n = 242). Unstable angina was defined according to EuroSCORE II criteria (rest angina requiring intravenous nitrates until arrival in the anesthetic room), whereas CCS class reflects baseline preoperative functional angina severity.*

Overall observed in-hospital mortality was 5.16% (13/252 patients). Analysis of mortality kinetics among non-survivors (*n* = 13) revealed an early clustering of fatalities during the immediate postoperative period: median time to death was 5 postoperative days (IQR: 3–10 days), with 92.3% (12/13) of deaths occurring between days 2 and 11, and the final fatality occurring on day 15. Compared with survivors, non-survivors presented significantly higher rates of CCS Class III angina (69% vs. 13%, *p* < 0.001) and recent MI within 90 days (69% vs. 37%, *p* = 0.021), a lower prevalence of prior MI > 90 days (15% vs. 44%, *p* = 0.043), higher baseline surgical risk scores (median EuroSCORE II: 2.09% vs. 1.10%, *p* < 0.001), as well as longer cardiopulmonary bypass (median 106 vs. 80 min, *p* = 0.001) and aortic cross-clamp times (median 80 vs. 61 min, *p* = 0.005) (Table 1). In-hospital mortality did not differ significantly between the retrospectively analyzed registry cohort (January 2014–June 2022: 5.86% [13/222]) and the prospectively enrolled cohort (July 2022–December 2024: 0% [0/30]; Fisher’s exact test, p = 0.375).

### Performance and Recalibration of International Risk Scores

Preoperative predicted mortality scores demonstrated a right-skewed low-risk distribution across the cohort: median EuroSCORE II was 1.10% (IQR: 0.79–1.69%; mean ± SD: 1.36% ± 0.88%; range: 0.50–8.70%), median Logistic EuroSCORE was 1.61% (IQR: 1.10–2.50%; mean ± SD: 2.28% ± 2.20%; range: 0.33–19.07%), and median STS-PROM score was 0.89% (IQR: 0.50–1.42%; mean ± SD: 1.09% ± 0.87%; range: 0.20–6.65%). All three models markedly underestimated observed mortality (5.16%), yielding O/E mortality ratios of 3.79 for EuroSCORE II, 2.26 for Logistic EuroSCORE, and 4.73 for STS-PROM.

In ROC analysis, the EuroSCORE II, Logistic EuroSCORE, and STS-PROM achieved AUCs of 0.806 (95% CI: 0.690–0.923), 0.796 (95% CI: 0.640–0.952), and 0.783 (95% CI: 0.684–0.883), respectively (Figure 1A, Table 3). Logistic calibration confirmed severe baseline risk underestimation and excessive risk compression (underfitting) for both the EuroSCORE II (calibration intercept α = 5.42; calibration slope β = 1.99, *p* < 0.001) and the STS-PROM score (α = 3.31; β = 1.40, *p* = 0.002) (Figure 2A–B). In sensitivity analysis comparing standard maximum likelihood recalibration with Firth-penalized recalibration for the EuroSCORE II, Firth penalization yielded slightly more conservative parameters (*α* = 5.19 *vs.* 5.42; *β* = 1.92 *vs.* 1.99), confirming estimation stability (Figure 3A–B).

**Figure 1.**
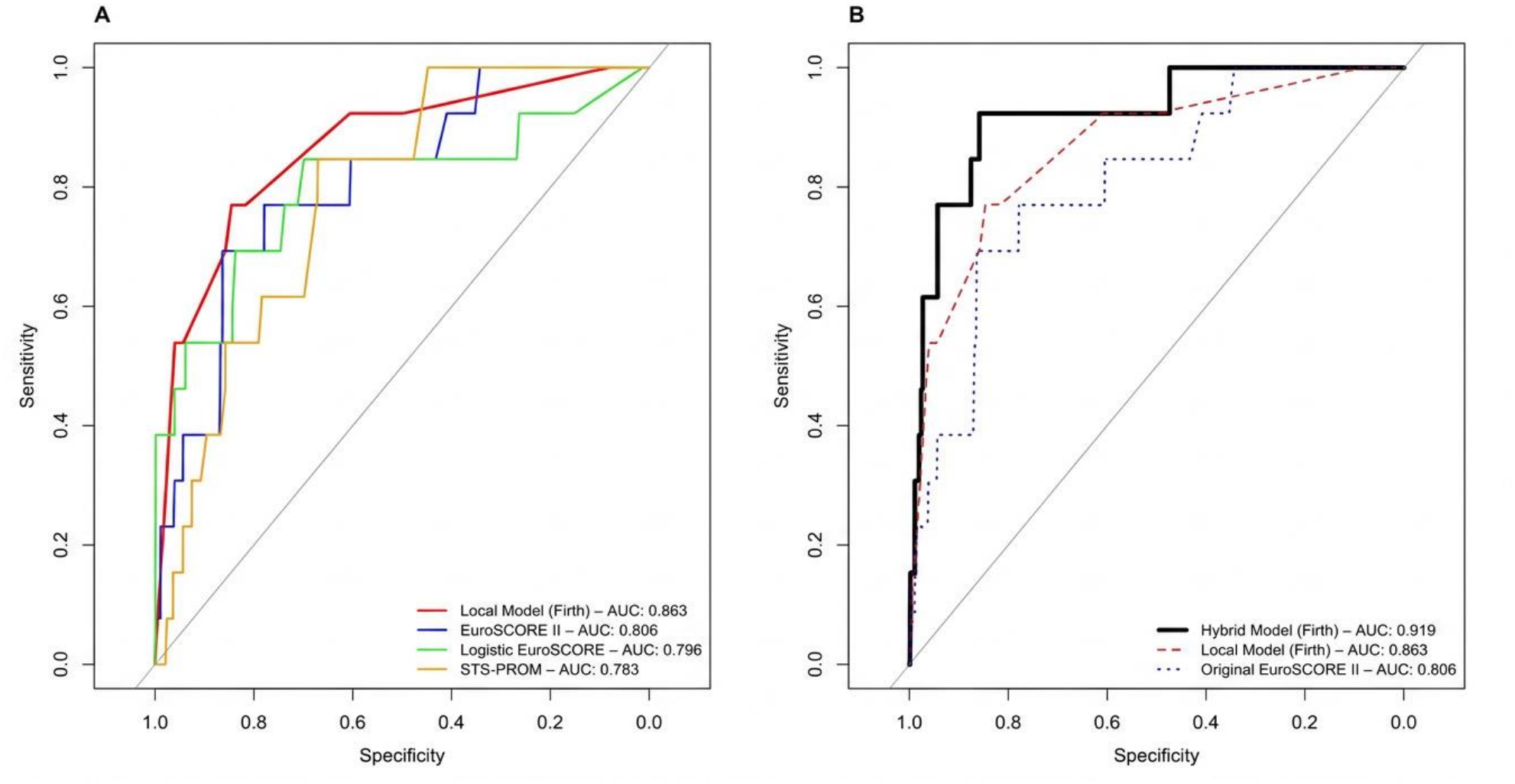
Receiver operating characteristic (ROC) curves comparing the discriminatory performance of risk models for predicting in-hospital mortality after isolated coronary artery bypass grafting (*N* = 252). (**A**) Discriminatory performance of the pure local Firth-penalized model (red curve, AUC = 0.863) compared with the unadjusted international algorithms: EuroSCORE II (blue curve, AUC = 0.806), Logistic EuroSCORE (green curve, AUC = 0.796), and STS-PROM (gold curve, AUC = 0.783). (**B**) Superior discrimination of the hybrid Firth-penalized EuroSCORE II model (solid black curve, AUC = 0.919; bootstrap optimism-corrected AUC = 0.901) compared with the pure local Firth model (dashed red curve, AUC = 0.863) and the original EuroSCORE II (dotted blue curve, AUC = 0.806; DeLong *p* = 0.003). The diagonal gray line indicates non-discriminatory performance (AUC = 0.500). *AUC: area under the receiver operating characteristic curve; EuroSCORE: European System for Cardiac Operative Risk Evaluation; STS-PROM: Society of Thoracic Surgeons Predicted Risk of Mortality*.

**Figure 2.**
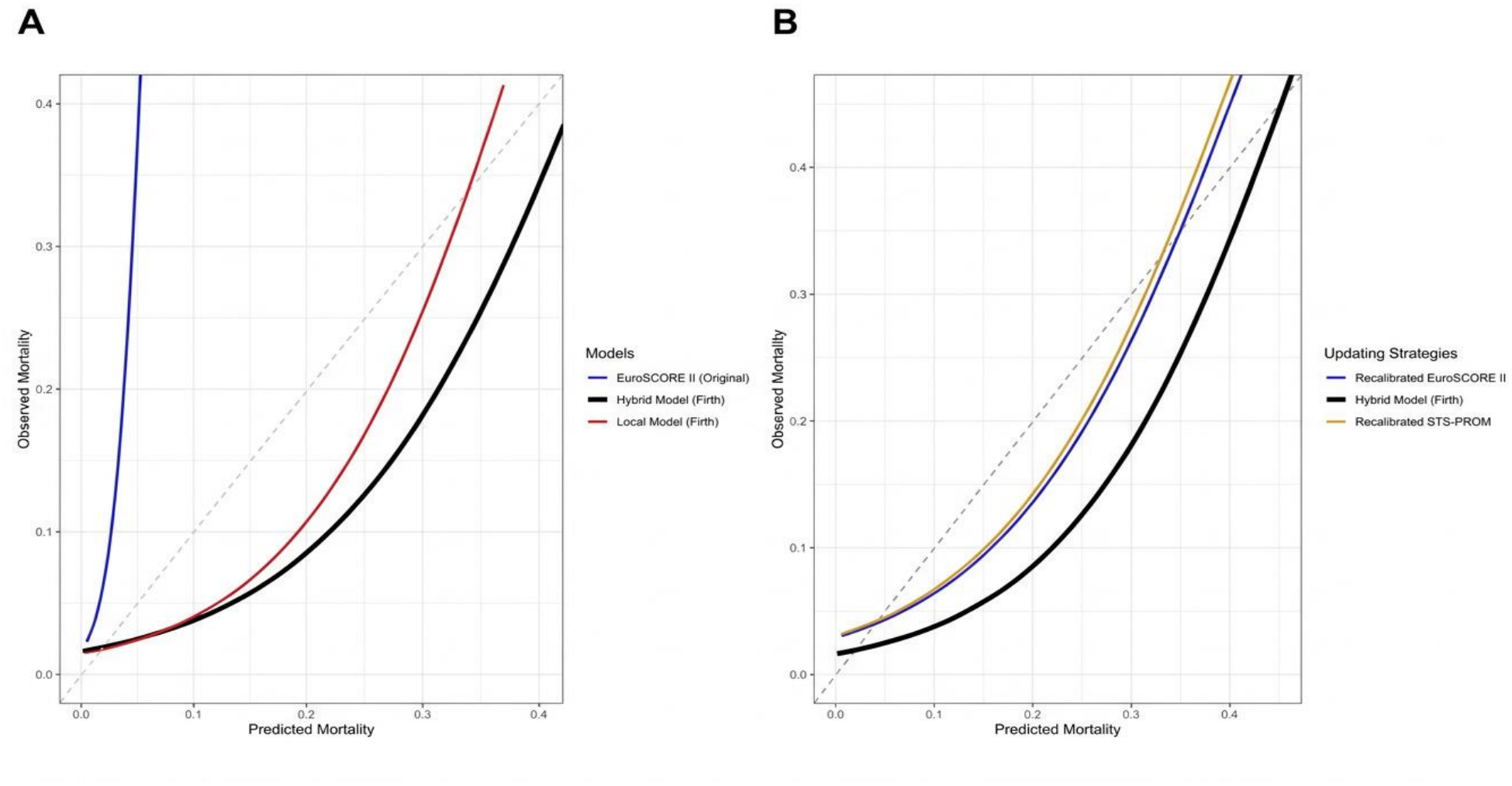
Calibration plots comparing predicted versus observed in-hospital mortality probabilities across risk models and updating strategies (*N* = 252). (**A**) Comparison of baseline calibration across models, illustrating severe risk underestimation by the original EuroSCORE II (solid blue curve; intercept *α* = 5.42, slope *β* = 1.99) alongside the pure local Firth model (solid red curve) and the hybrid Firth model (solid black curve). (**B**) Comparison of model-updating strategies, contrasting simple intercept-slope recalibration of the EuroSCORE II (solid blue curve) and STS-PROM (solid gold curve) against the hybrid Firth-penalized EuroSCORE II model (solid black curve; apparent intercept *α* = 0.129, apparent slope *β* = 1.079, bootstrap-corrected slope = 1.010). The dashed gray diagonal line represents ideal calibration. *EuroSCORE: European System for Cardiac Operative Risk Evaluation; STS-PROM: Society of Thoracic Surgeons Predicted Risk of Mortality*.

**Figure 3.**
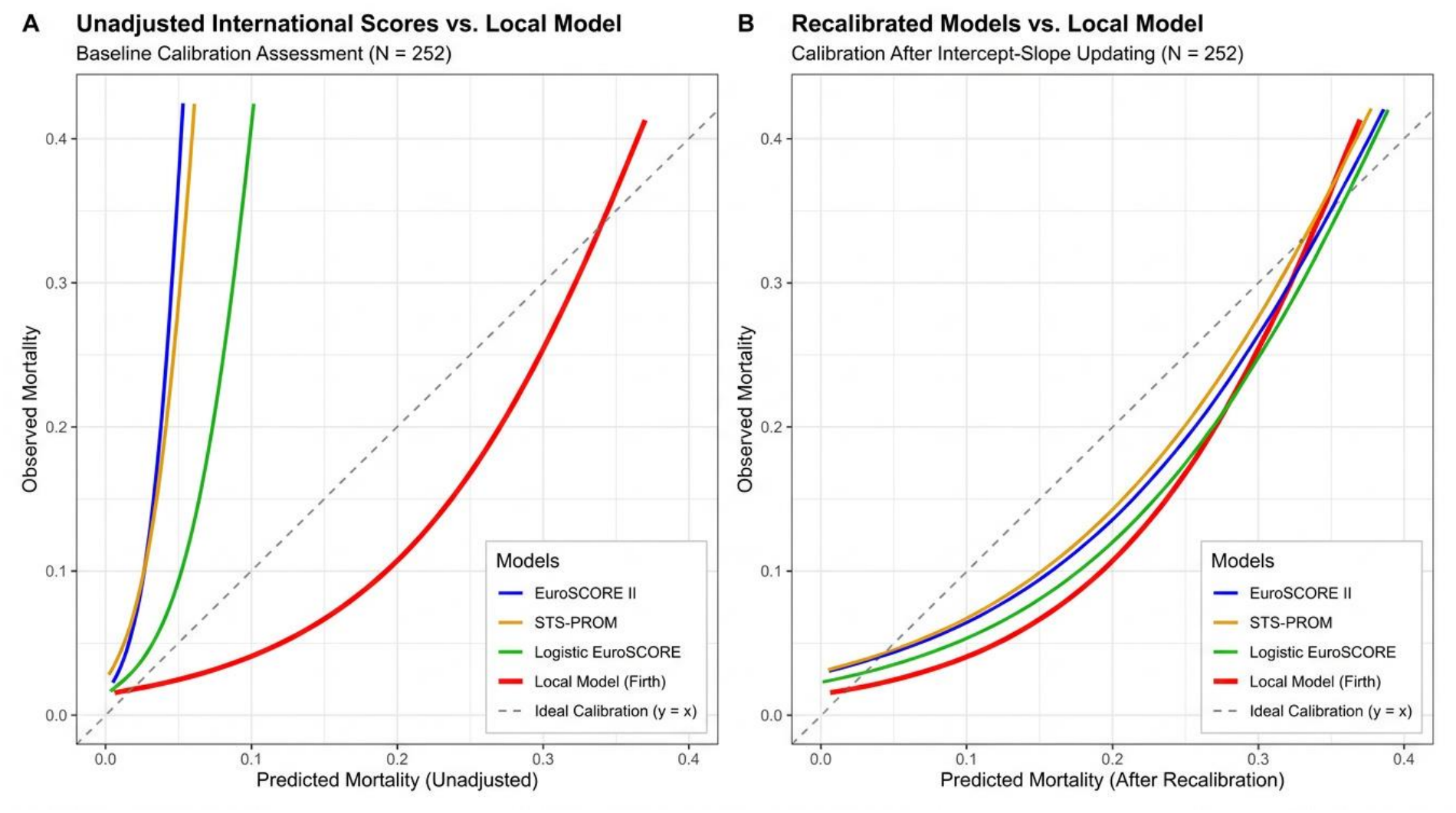
Calibration curves comparing the three international risk algorithms with the pure local Firth-penalized model before and after intercept-slope logistic recalibration (*N* = 252). (**A**) Baseline calibration assessment of the unadjusted international scores, EuroSCORE II (blue curve), STS-PROM (gold curve), and Logistic EuroSCORE (green curve), demonstrating severe risk underestimation compared with the pure local Firth model (thick red curve). (**B**) Calibration curves following intercept-slope logistic updating, showing alignment of the recalibrated EuroSCORE II, STS-PROM, and Logistic EuroSCORE toward the ideal calibration line alongside the pure local Firth model. The dashed gray diagonal line indicates ideal calibration (*y* = *x*). *EuroSCORE: European System for Cardiac Operative Risk Evaluation; STS-PROM: Society of Thoracic Surgeons Predicted Risk of Mortality*.

### Sensitivity to Cardiometabolic Comorbidity Clustering

A combined triad of hypertension, diabetes mellitus, and renal impairment was present in 21.8% (55/252) of patients. Patients exhibiting this triad were significantly older (mean age: 64.1 ± 8.4 vs. 59.3 ± 8.8 years, *p* < 0.001) and were assigned higher predicted scores by both the EuroSCORE II (1.80% ± 1.30% vs. 1.24% ± 0.70%, *p* = 0.002) and STS-PROM (1.55% ± 1.20% vs. 0.97% ± 0.70%, *p* < 0.001), whereas the Logistic EuroSCORE showed no significant difference (2.88% ± 3.20% vs. 2.11% ± 1.80%, *p* = 0.089). However, although observed mortality was numerically higher in the triad-positive group (7.27% [4/55] vs. 4.57% [9/197], *p* = 0.110), both modern international algorithms still underestimated actual mortality more than fourfold.

### Local Firth Model and Hybrid EuroSCORE II Performance

In univariable Firth analysis, severe CCS angina (Class III–IV vs. Class 0–II; OR = 16.20, 95% CI: 4.99–66.67, *p* < 0.001) and recent MI (< 90 days; OR = 3.55, 95% CI: 1.17–12.45, *p* = 0.025) were strongly associated with in-hospital mortality (Table 2). In multivariable Firth-penalized logistic regression, CCS Class III angina (vs. Class 0; OR = 10.96, 95% CI: 1.19– 1463.55, *p* = 0.031) and recent MI (< 90 days; OR = 3.59, 95% CI: 1.11–13.42, *p* = 0.033) emerged as the sole independent local predictors (Table 2). The wide upper confidence bound for CCS Class III angina reflected sparse events in the asymptomatic reference group (*n* = 15, 0 deaths). CCS Class IV angina showed an elevated point estimate without reaching statistical significance (OR = 6.16, 95% CI: 0.28–960.82, *p* = 0.249), reflecting the small sample size of this subgroup (*n* = 8, 1 death). In a sensitivity analysis collapsing angina severity into a binary composite (CCS Class III–IV vs. Class 0–II; multivariable OR = 15.67, 95% CI: 4.76–65.22, *p* < 0.001), model discrimination remained comparable to the primary 5-category specification (AUC 0.855 vs. 0.863; DeLong’s test, *p* = 0.157). The pure local Firth model achieved an AUC of 0.863 (SE = 0.042; 95% CI: 0.780–0.946; likelihood ratio χ² = 26.41) (Figure 1A, Table 3).

**Table 2.** Univariable and Multivariable Firth-Penalized Logistic Regression Analysis for In-Hospital Mortality (*N* = 252)

| **Preoperative Variable** | **Univariable OR (95% CI)** | **Univariable *p*-value** | **Multivariable Firth OR (95% CI)** | **Multivariable *p*-value** |
|---|---|---|---|---|
| Angina CCS Class III–IV (vs. Class 0–II) | 16.20 (4.99–66.67) | < 0.001 | — | — |
| Angina CCS Class I (vs. Class 0) | — | — | 0.40 (0.00–76.38) | 0.659 |
| Angina CCS Class II (vs. Class 0) | — | — | 0.87 (0.08–120.38) | 0.931 |
| Angina CCS Class III (vs. Class 0) | — | — | 10.96 (1.19–1463.55) | 0.031 |
| Angina CCS Class IV (vs. Class 0) | — | — | 6.16 (0.28–960.82) | 0.249 |
| Severe renal impairment | 6.28 (0.60–37.54) | 0.109 | — | — |
| Recent myocardial infarction (< 90 days) | 3.55 (1.17–12.45) | 0.025 | 3.59 (1.11–13.42) | 0.033 |
| Diabetes mellitus (overall) | 2.59 (0.74–13.57) | 0.144 | — | — |
| Extracardiac arteriopathy | 2.10 (0.39–7.75) | 0.344 | — | — |
| Age (per year) | 1.04 (0.98–1.12) | 0.188 | — | — |
| Prior myocardial infarction (> 90 days) | 0.28 (0.05–0.97) | 0.043 | — | — |

**Abbreviations:** CCS, Canadian Cardiovascular Society; CI, confidence interval; OR, odds ratio.
**Note:** In univariable screening, angina severity was initially evaluated as a binary composite (CCS Class III–IV vs. Class 0–II). For the multivariable Firth-penalized logistic regression model, individual CCS classes were retained using Class 0 (n = 15, 0 deaths) as the reference category to preserve clinical granularity across angina severity levels; this zero-event reference group accounts for the wide confidence intervals observed. In the subsequent hybrid EuroSCORE II model, the overall 5-category CCS classification remained highly significant (profile penalized likelihood ratio χ<sup>2</sup> = 16.66, df = 4, p = 0.002; CCS Class III β = 1.858, p = 0.132).

When integrating these local predictors with the logit-transformed EuroSCORE II into the hybrid Firth-penalized model (overall likelihood ratio χ² = 36.02 on 6 df, p < 0.001), all three components contributed significantly on profile penalized likelihood ratio testing: the overall 5-category CCS angina classification (χ² = 16.66, 4 df, p = 0.002), the logit-transformed EuroSCORE II (β = 1.678, 95% CI: 0.601–2.962, p = 0.002), and recent MI within 90 days (β = 1.507, 95% CI: 0.232–3.006, p = 0.020). Relative to asymptomatic patients (CCS Class 0; intercept β₀ = 3.082), individual regression coefficients were negative for mild angina (CCS Class I: β = −1.013, p = 0.628; CCS Class II: β = −0.553, p = 0.740) and strongly positive for severe angina (CCS Class III: β = 1.858, p = 0.132; CCS Class IV: β = 1.656, p = 0.303).

The hybrid EuroSCORE II achieved the highest discriminative performance (apparent AUC = 0.919, DeLong p = 0.003 vs. original EuroSCORE II) (Figure 1B), superior overall accuracy (apparent Brier score = 0.036 vs. 0.050; bootstrap-corrected Brier score = 0.042), and near-ideal calibration (apparent calibration intercept = 0.129; apparent calibration slope = 1.079) (Figure 2A–B, Table 3). Internal validation across 1,000 bootstrap resamples confirmed the robustness and stability of the hybrid EuroSCORE II model, yielding a mean optimism of 0.019, a bootstrap optimism-corrected AUC of 0.901, and a bootstrap-corrected calibration slope of 1.010, indicating minimal overfitting. At the optimal Youden cut-off of 6.40%, the hybrid model yielded 69.2% sensitivity, 82.0% specificity, and a 98.0% negative predictive value. The final fitted Hybrid EuroSCORE II equation for clinical risk calculation is:

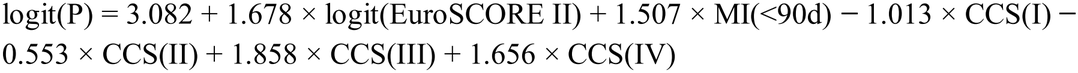

with predicted mortality probability P = 1 / [1 + exp(−logit(P))], where logit(EuroSCORE II) = ln[EuroSCORE II / (1 − EuroSCORE II)] (expressed as a proportion between 0 and 1).

**Table 3.** Comparative Predictive Performance Across International Scores, the Local Firth Model, and the Hybrid EuroSCORE II Model (*N* = 252)

| **Performance Domain & Metric** | **STS-PROM** | **Logistic EuroSCORE** | **Original EuroSCORE II** | **Local Model (Firth)** | **Hybrid Model (ES II + Local)** |
|---|---|---|---|---|---|
| **Discrimination** |  |  |  |  |  |
| Apparent AUC | 0.783 | 0.796 | 0.806 | 0.863 | 0.919 |
| Standard Error (SE) | 0.051 | 0.080 | 0.059 | 0.042 | 0.040 |
| 95% Confidence Interval | 0.684–0.883 | 0.640–0.952 | 0.690–0.923 | 0.780–0.946 | 0.840–0.998 |
| Bootstrap-Corrected AUC (1,000 resamples) | — | — | — | — | 0.901 |
| DeLong *p*-value (vs. EuroSCORE II) | — | — | Reference | — | 0.003 |
| **Overall Accuracy & Model Fit** |  |  |  |  |  |
| Apparent Brier Score | — | — | 0.050 | — | 0.036 |
| Bootstrap-Corrected Brier Score | — | — | — | — | 0.042 |
| Likelihood Ratio χ<sup>2</sup> | — | — | — | 26.41 | 36.02 |
| **Calibration** |  |  |  |  |  |
| Observed-to-Expected (O/E) Ratio | 4.73 | 2.26 | 3.79 | — | — |
| Apparent Calibration Intercept (Ideal = 0) | 3.31 | — | 5.42 | — | 0.129 |
| Apparent Calibration Slope (Ideal = 1) | 1.40 | — | 1.99 | — | 1.079 |
| Bootstrap-Corrected Calibration Slope | — | — | — | — | 1.010 |
| **Classification (Optimal Cut-off)** |  |  |  |  |  |
| Optimal Cut-off (Youden Index) | — | — | 1.93% | — | 6.40% |
| Sensitivity / Specificity | — | — | 69.2% / 86.2% | — | 69.2% / 82.0% |
| Negative Predictive Value (NPV) | — | — | — | — | 98.0% |

**Abbreviations:** AUC, area under the receiver operating characteristic curve; ES II, EuroSCORE II; NPV, negative predictive value; O/E, observed-to-expected; SE, standard error; STS-PROM, Society of Thoracic Surgeons Predicted Risk of Mortality.
*Note: Internal validation of the hybrid model was performed using 1,000 bootstrap resamples (mean optimism = 0.019).*

Repeated stratified 5-fold cross-validation (100 repeats) supported the robustness of out-of-sample discrimination, yielding a mean pooled out-of-fold AUC of 0.879 (2.5th–97.5th percentile range across repeats: 0.851–0.901), consistent with the bootstrap optimism-corrected AUC (0.901). Compared with the original EuroSCORE II, the hybrid model demonstrated improved reclassification, with a continuous NRI of +0.825 (95% CI: +0.420 to +1.079), a categorical NRI of +0.756 (95% CI: +0.557 to +0.869) at the exploratory 6.40% risk threshold, and an IDI of +0.267 (95% CI: +0.154 to +0.386). The categorical NRI comprised a +92.3% event component (12/13 non-survivors correctly reclassified) and a −16.7% non-event component among survivors. In optimism-corrected decision curve analysis, the hybrid model maintained a higher net benefit across the evaluated mortality probability thresholds (1%–25%). At the exploratory 6.40% threshold, the hybrid model achieved a bootstrap-corrected net benefit of +0.033 (95% CI: +0.011 to +0.065; incremental net benefit over EuroSCORE II: +0.034, 95% CI: +0.011 to +0.065), and at a 10% threshold, a corrected net benefit of +0.024 (95% CI: +0.005 to +0.056), whereas the net benefit of EuroSCORE II alone approached zero above approximately 4.5% (Figure 4).

**Figure 4.**
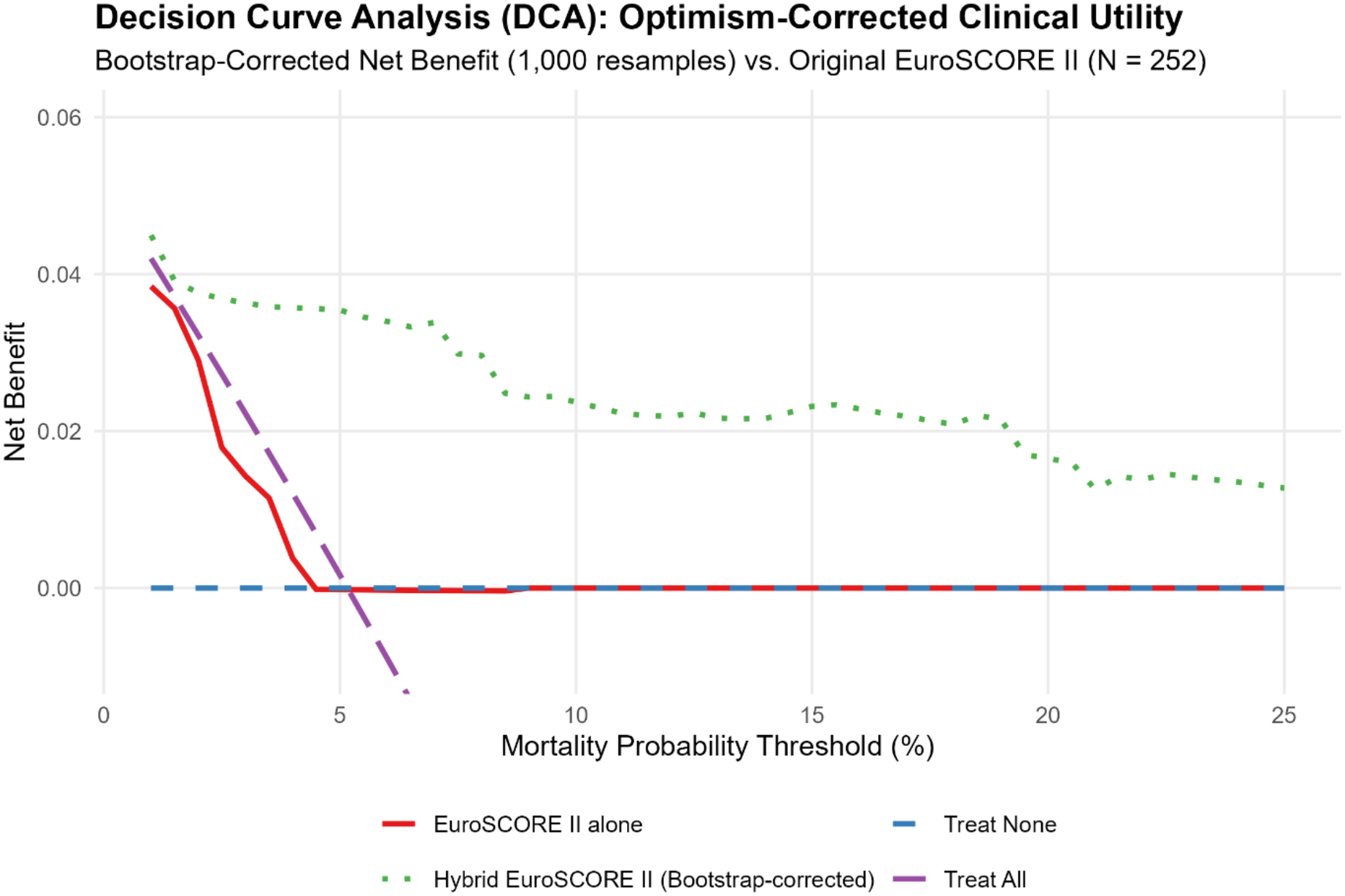
Optimism-corrected decision curve analysis (DCA) evaluating the preoperative clinical net benefit of the Hybrid EuroSCORE II model compared with the original EuroSCORE II across mortality probability thresholds (N = 252). Evaluated via 1,000 bootstrap resamples, the hybrid Firth-penalized model (dotted green curve) consistently achieves a higher net clinical benefit than the original EuroSCORE II alone (solid red curve), the “treat all” strategy (dashed purple line), and the “treat none” strategy (dashed blue line) across the entire clinically relevant threshold range (1% to 25%).

### Clinical Risk Reclassification Scenarios

To illustrate bedside clinical utility, four representative patient profiles sharing an identical baseline EuroSCORE II of 2.00% were simulated (Table 4). While the original EuroSCORE II assigns uniform low risk regardless of CCS Class III angina, the hybrid model stratified predicted mortality across a 44-fold gradient: 1.10% for stable angina (CCS Class I) without recent MI, 5.00% for CCS Class I with recent MI (< 90 days), 16.90% for CCS Class III angina without recent MI, and 47.90% when CCS Class III angina coexisted with a recent MI (Table 4).

**Table 4.** Clinical Risk Reclassification Scenarios Comparing Predicted Mortality Between the Original EuroSCORE II and the Hybrid Firth Model.

| **Clinical Patient Profile (Baseline EuroSCORE II = 2.00%)** | **Original EuroSCORE II** | **Hybrid Model Predicted Risk** | **Relative Risk Multiplier** |
|---|---|---|---|
| Mild angina (CCS Class I) + No recent MI | 2.00% | 1.10% | 0.55× |
| Mild angina (CCS Class I) + Recent MI (< 90 days) | 2.00% | 5.00% | 2.50× |
| Severe effort angina (CCS Class III) + No recent MI | 2.00% | 16.90% | 8.45× |
| Severe effort angina (CCS Class III) + Recent MI (< 90 days) | 2.00% | 47.90% | 23.95× |

**Abbreviations:** CCS, Canadian Cardiovascular Society; MI, myocardial infarction.
*Note: Predicted probabilities were derived from the Firth-penalized hybrid EuroSCORE II equation at a fixed baseline EuroSCORE II of 2.00% (representing a 43.5-fold risk gradient between the lowest- and highest-risk profiles).*

## Discussion

Accurate preoperative risk prediction is fundamental to clinical decision-making, informed patient consent, and perioperative resource allocation in cardiac surgery. In this study of 252 consecutive patients undergoing isolated CABG in Algeria, we evaluated the transportability of three established international risk scores and demonstrated the superiority of a novel hybrid model updating approach. Consistent with the meta-analyses by Sullivan et al. across 22 validation studies and Biancari et al., both the EuroSCORE II and STS-PROM demonstrated acceptable baseline discrimination in our cohort, yet failed to maintain calibration when transposed outside their Western derivation populations. Our main findings are threefold: (1) the EuroSCORE II, Logistic EuroSCORE, and STS-PROM substantially underestimated actual in-hospital mortality (5.16%), yielding O/E mortality ratios ranging from 2.26 to 4.73; (2) simple intercept-slope logistic recalibration corrected average risk bias but failed to capture specific local risk gradients; and (3) extending the EuroSCORE II with local markers of coronary instability via Firth’s penalized logistic regression yielded a hybrid model with superior discrimination (apparent AUC 0.919 vs. 0.806, *p* = 0.003) and near-ideal calibration (intercept 0.129; slope 1.079).

The systematic underestimation of operative mortality by unadjusted Western risk algorithms observed in our cohort confirms and extends earlier preliminary investigations conducted by our group at Mustapha Pacha University Hospital. In those initial validation studies, we demonstrated that while both EuroSCORE II and STS-PROM maintained acceptable discriminatory performance in Algerian patients undergoing isolated CABG, they significantly underestimated observed 30-day mortality, underscoring the need for local recalibration or a tailored regional model. Similar calibration drift has been widely reported across Middle Eastern, South Asian, and East Asian surgical cohorts [9, 18–20]. By moving beyond external validation to formal statistical recalibration and the development of a parsimonious, Firth-penalized hybrid model combining EuroSCORE II with locally relevant predictors, the present study directly addresses this clinical gap in North Africa. Although the historical Logistic EuroSCORE exhibited a slightly lower observed-to-expected (O/E) ratio (2.26) than the EuroSCORE II (3.79), consistent with its well-known tendency to overestimate risk in modern Western practice [3], it still substantially underestimated mortality in our cohort.

Both the EuroSCORE II and STS-PROM were developed from predominantly European and North American registries characterized by earlier coronary diagnosis and broader access to timely primary percutaneous coronary intervention. In contrast, our Algerian surgical population exhibited a particularly aggressive atherosclerotic phenotype, including a 65% prevalence of diabetes mellitus and 73% three-vessel coronary disease. Notably, left ventricular systolic dysfunction in our cohort was independent of patient age (*p* = 0.361), affecting patients as young as 43 years, indicating that myocardial impairment was driven primarily by premature, aggressive ischemic heart disease rather than age-related senescence. Furthermore, mortality kinetics revealed a marked early clustering of fatalities, with a median time to death of 5 postoperative days and 92.3% of deaths occurring within the first 11 days, reflecting acute perioperative hemodynamic vulnerability. Interestingly, while modern algorithms appropriately increased predicted risk scores in patients clustering hypertension, diabetes, and renal impairment (*p* ≤ 0.002), they still underestimated mortality in this subgroup more than fourfold (1.80% predicted by EuroSCORE II vs. 7.27% observed), confirming that acute coronary instability rather than chronic metabolic burden alone drives early postoperative lethality in our setting.

Remarkably, both local predictors retained in our hybrid model, recent MI (< 90 days) and CCS Class III angina, represent refinements of clinical domains already partially embedded within the original EuroSCORE II rather than entirely unrelated variables. First, although recent MI within 90 days is included in the standard EuroSCORE II algorithm, it remained a strong independent predictor when added alongside the logit-transformed EuroSCORE II (*p* = 0.002). This indicates that the original European regression weight substantially underestimates the prognostic impact of recent myocardial injury in our setting, likely due to longer delays to revascularization and extensive diffuse coronary lesions. Second, whereas the original EuroSCORE II assigns risk weight exclusively to rest angina requiring intravenous nitrates (unstable angina / CCS Class IV), our findings demonstrate that lowering this clinical threshold to include CCS Class III angina captures a critical subgroup of patients with severe effort-induced ischemia who accounted for 69% of all observed deaths yet were classified as low-to-moderate risk by standard scoring.

Notably, although the individual dummy contrasts for CCS Class III (β = 1.858, p = 0.132) and Class IV (β = 1.656, p = 0.303) against the zero-event CCS Class 0 reference group attenuated in significance due to partial collinearity with the baseline EuroSCORE II and our modest event count, the overall 5-category CCS factor remained the strongest contributor to the hybrid equation (χ² = 16.66, df = 4, p = 0.002). This reflects a pronounced prognostic step-up between mild-to-moderate angina (Classes I–II) and severe angina (Classes III–IV) even after adjustment for baseline European risk weights.

From a methodological standpoint, our results align with international multicenter analyses emphasizing the necessity of updating and refitting the EuroSCORE II specifically for isolated CABG cohorts to overcome procedure- and region-specific calibration drift. While our pure local Firth model achieved good discrimination (AUC 0.863), integrating the logit-transformed EuroSCORE II significantly improved overall model fit (likelihood ratio χ² increasing from 26.41 to 36.02, *p* = 0.002) because the international framework preserves essential systemic predictors, such as renal function, age, and LVEF, that were underpowered in our local sample alone. Simultaneously, applying Firth’s penalized likelihood method prevented small-sample overfitting and quasi-complete separation. Furthermore, our clinical reclassification scenarios demonstrate why simple intercept-slope logistic recalibration is insufficient in this setting: because recalibration applies a uniform adjustment, it assigns an identical corrected risk to all patients sharing a baseline EuroSCORE II of 2.00%, remaining blind to severe symptomatic ischemia. By contrast, our hybrid Firth model uncovered a 44-fold risk gradient (1.10% to 47.90%) across these seemingly low-risk patients (Table 4), providing a well-calibrated bedside tool to guide Heart Team decisions, preoperative optimization, and perioperative hemodynamic monitoring.

More recently, Drăgan and Drăgan [21] applied Firth’s penalized logistic regression to integrate EuroSCORE II with the preoperative CK-MB/CK ratio and the early postoperative vasoactive-inotropic score in a Romanian cohort. While their approach incorporates perioperative and postoperative information, our hybrid model was specifically designed for preoperative risk stratification, relying exclusively on routinely available clinical variables before surgery. By incorporating baseline CCS angina severity (particularly CCS class III) and recent myocardial infarction (< 90 days) alongside EuroSCORE II, our model provides a clinically accessible bedside approach to preoperative risk assessment. Its apparent AUC was 0.919, compared with 0.908 reported in the Romanian study; however, these estimates derive from different cohorts and should not be interpreted as evidence of superior discrimination.

Furthermore, optimism-corrected decision curve analysis confirmed that this reclassification translates into tangible clinical net benefit across the entire 1% to 25% threshold spectrum, whereas the unadjusted EuroSCORE II ceased to provide net benefit above a 4.5% mortality threshold due to systematic risk underestimation.

## Limitations

Several limitations should be acknowledged. First, this was a single-center ambispective study with a moderate sample size (N = 252) and a limited number of mortality events (n = 13), which resulted in wide profile-likelihood confidence intervals for individual CCS categories (including CCS Class III angina) due to the absence of mortality events in the CCS Class 0 reference group (n = 15) and the small sample size of the CCS Class IV subgroup (n = 8), despite Firth penalization; nevertheless, sensitivity analysis confirmed that alternative binary grouping did not alter model discrimination. Second, although both bootstrap internal validation (optimism-corrected AUC 0.901; corrected calibration slope 1.010) and repeated stratified 5-fold cross-validation (mean AUC 0.879) supported internal stability, repeated partitioning of the same 252-patient cohort quantifies internal sampling variability rather than external generalizability across independent populations. With only 13 in-hospital deaths, each test fold contained approximately 2–3 events, meaning that out-of-fold discrimination, estimated regression coefficients, and event-level reclassification (where a single death represents 7.7% of observed events) remain sensitive to event composition. While Firth’s penalized likelihood method mitigates small-sample bias and reduces the risk of separation-related estimation problems, it does not eliminate the statistical uncertainty inherent in a low event count. Accordingly, net benefit and reclassification estimates, particularly at the exploratory cohort-derived 6.40% Youden threshold, should be considered hypothesis-generating until independently validated in larger external multicenter cohorts, ideally including populations from Algeria and other North African countries. Finally, our analysis focused on in-hospital mortality, and longer-term follow-up data were not evaluated.

## Conclusions

In Algerian patients undergoing isolated CABG, standard international risk scores substantially underestimated operative mortality. Updating the EuroSCORE II by incorporating region-specific markers of coronary instability, namely CCS Class III angina and recent myocardial infarction (< 90 days), through Firth’s penalized logistic regression improved both discrimination and calibration. These findings support the potential of this hybrid model as an internally validated approach to preoperative risk stratification, pending external validation in larger multicenter cohorts.

## Data Availability

All data produced in the present study are available upon reasonable request to the corresponding author, subject to institutional ethical approval and patient anonymization requirements.

## Author Contributions

K. Khacha: Conceptualization, Investigation, Data curation, Formal analysis, Software, Visualization, Writing – original draft. C. J. Benharrats: Validation, Writing – review & editing. A. Lakehal: Methodology, Formal analysis, Validation, Writing – review & editing. M. E. A. Nouar: Conceptualization, Supervision, Project administration, Validation, Writing – review & editing. All authors have read and approved the final manuscript.

## Declaration of Generative AI and AI-assisted technologies in the writing process

During the preparation of this work, the authors used Google Gemini solely for the purpose of English translation, language polishing, and figure label formatting. After using this tool, the authors carefully reviewed, verified, and edited the content as needed and take full responsibility for the accuracy, integrity, and originality of the final published article. No AI tools were used for data analysis, statistical interpretation, or generating scientific conclusions.

